# Ambulatory Hip and Knee Joint Replacement at Scale in the NHS: A Service Evaluation of the South West Ambulatory Orthopaedic Centre

**DOI:** 10.64898/2026.11.24.26368670

**Authors:** RJS Jones, A Kassam, JP Evans, M Stocker, N Mathieu, SJ Whitehouse, P Budden, S Butler, S Lewis, JT Evans, J Howell, SE Lamb

## Abstract

**Objectives:** To describe the development, implementation and outcomes of a default high-volume ambulatory joint replacement pathway, and to evaluate its role as a scalable model for elective orthopaedic care within the NHS.

**Methods:** A retrospective service evaluation was undertaken of the first 2000 consecutive lower-limb joint replacement procedures performed at the South West Ambulatory Orthopaedic Centre (SWAOC) between March 2022 and July 2024. SWAOC is a dedicated elective orthopaedic hub delivering ambulatory hip and knee joint replacement for patients from across the South West of England. Outcomes were assessed in accordance with Get It Right First Time (GIRFT)-recommended metrics and included length of stay, discharge timing, transfer to the base hospital, 30-day reattendance, return to theatre, patient experience, analgesic use, patient-reported outcome measures and revision/reoperation events. Two-year revision and reoperation outcomes were assessed where records were available.

**Results:** 1019 total hip replacements, 825 total knee replacements and 156 partial knee replacements were performed. Mean age was 67.5 years; 326 procedures involved patients with ASA grade 3. Mean length of stay was 18.4 hours/0.77 days (95% CI 17.9, 18.9 hours), with 57.8% discharged on the day of surgery and 99.1% discharged by day one. Thirty-day reattendance occurred in 1.7% of patients, with 0.6% requiring transfer of care and 0.3% returning to theatre. At 2-years, revision estimate was 0.76% for hip replacement and 0.58% for knee replacement. Patient satisfaction was high, with 98.9% reporting good or very good experience. PROMs analysis in a subset of hip replacements demonstrated an average Oxford Hip Score improvement of 25.7 points, exceeding national benchmarks.

**Conclusions:** Ambulatory joint replacement can be delivered safely and effectively at scale across a broad, unselected patient population. The SWAOC model demonstrates that pathway standardisation and system redesign can achieve excellent clinical and patient-reported outcomes while substantially reducing length of stay. This approach provides a scalable blueprint for high-volume elective orthopaedic care and supports the continued development of dedicated elective hubs within the NHS.

## Introduction

Elective orthopaedic services in England are under sustained pressure from increasing demand, workforce limitations, and system inefficiencies. The burden of musculoskeletal disease continues to rise, with orthopaedic joint replacement, specifically of the hip and knee, accounting for a substantial proportion of surgical activity and healthcare expenditure^(1, 2)^. In 2015, the publication of The Getting It Right First Time (GIRFT) report highlighted significant unwarranted variation in orthopaedic practice, including differences in surgical volume, implant use, outcomes between units alongside endemic inefficiencies in pathway delivery^(3)^. Furthermore, the association between these system level variations and the consequent reduction in care quality and increased costs were highlighted, prompting the need for strategic transformation programmes^(3)^.

A key recommendation from GIRFT and subsequent NHS policy, targeting system level variation, has been the development of networked elective care pathways and the concentration of activity within high-volume centres^(3)^. Evidence from comprehensive registry and observational studies has long demonstrated that higher surgical volumes are associated with improved outcomes, reduced complications, and greater efficiency^(4, 5)^, but despite this, a substantial proportion of orthopaedic procedures in England have historically been conducted at relatively low volumes and across numerous locations, despite geographic proximity^(3)^.

In parallel, the NHS has faced an unprecedented elective surgery backlog following the COVID-19 pandemic, with over six million patients awaiting planned care^(1, 6)^. Therefore, elective surgical hubs, that deliver high-volume low-complexity (HVLC) interventions, have emerged as a central component of the national recovery strategy. These hubs are defined as ring-fenced units, delivering planned surgery with dedicated staff, theatres, and pathways, designed to protect elective care from disruption by emergency demand and ultimately provide improvements in patient care^(7)^.

Recent evidence from early adopting centres has strengthened the case for elective hubs. A national causal evaluation across surgical specialities, using generalised synthetic control methods, demonstrated that hospitals with newly established hubs achieved a 21.9% increase in high-volume low-complexity surgical activity, while established hubs showed greater resilience post pandemic, with sustained increases in activity and reduced length of stay^(8)^. Qualitative evaluations further highlight additional benefits, including improved staff wellbeing, enhanced predictability of workflows, and improved patient experience, although persistent challenges remain around workforce capacity and retention, and the speed of system integration^(7, 9)^.

Within orthopaedics, the hub model and the concept of HVLC surgery, which focuses on standardised, protocol driven delivery of common procedures, principally aligns with the delivery of hip and knee replacement^(10, 11)^. National initiatives have increasingly emphasised HVLC pathways in orthopaedics as a mechanism to improve throughput, reduce variation, and optimise resource utilisation^(10, 12)^. However, the majority of active pathways preference a selective approach, whereby only younger, fitter patients are preferred for an ambulatory pathway^(13, 14)^.

The South West Ambulatory Orthopaedic Centre (SWAOC) represents a regional implementation of the HVLC model, designed to deliver high-volume elective orthopaedic surgery within a protected, streamlined environment. In line with national strategy, the centre aims to improve productivity, reduce waiting times, and enhance patient outcomes through pathway standardisation and ring-fenced capacity^(7)^. Designed in close collaboration with the GIRFT strategy team, the early efficiency of SWAOC was scrutinised and analysis of the short term outcome of the first 492 patients laid the foundations for the 2023 GIRFT Orthopaedic Elective surgery guide for ambulatory hip and knee surgery, which recommended the key principles that underpinned the early success of SWAOC^(10)^. Along with the carefully constructed pathway it is notable that the first guiding standard of the GIRFT SWAOC collaboration is that all patients are placed on an ambulatory pathway as default, regardless of performance status, with the exception of those requiring enhanced postoperative care in a high-dependency environment.

The aim of this study is to present a mid-term service evaluation of the South West Ambulatory Orthopaedic Centre (SWAOC), examining its development, operational design, and performance against GIRFT-recommended metrics. The findings are interpreted within the context of national policy and emerging evidence on elective hubs, to assess the model’s potential to improve patient outcomes, efficiency, and system resilience in hip and knee replacement delivery.

## Methods

### Study design and setting

A retrospective analysis of prospectively collected data was conducted of the first 2000 consecutive hip and knee joint replacement procedures (total hip replacement (THR), total knee replacement (TKR) and partial knee replacement (PKR)) performed at SWAOC between March 2022 and July 2024. SWAOC operates as a dedicated regional elective orthopaedic hub with two operating theatres, recovery facilities, and a short-stay ward environment designed specifically for ambulatory care. Procedures were performed by 34 consultant surgeons across five NHS trusts within the South West, reflecting a regional collaborative model of care delivery led by the One Devon Integrated Care System and under the governance of the Royal Devon University Hospital NHS Foundation Trust.

Patients were selected from joint replacement waiting lists within each Trust. Exclusion criteria were limited to those anticipated to require higher-level perioperative care, including patients requiring HDU or ITU support, those undergoing renal dialysis, or those with recent major cardiovascular events. There was no routine exclusion based on age, comorbidity or social circumstances.

Whilst for an initial brief period more conservative patient selection was employed to enable, staff to become confident in working on an isolated site, over time, over time, as confidence in the pathway increased, selection criteria were progressively relaxed, resulting in inclusion of patients with higher ASA grades and greater comorbidity burden.

### Ambulatory pathway design

The SWAOC pathway was designed to address common barriers to early discharge through a series of coordinated interventions:

#### Pre-operative phase

Patients underwent a nurse-led pre-operative assessment, supported by therapy triage questions to identify those requiring additional physiotherapy input. A comprehensive education programme, including written materials and a bespoke video library, was used to set expectations regarding early mobilisation, discharge timelines and postoperative pain (Appendix).

#### Intra-operative phase

Standardised enhanced recovery anaesthetic protocols were implemented to minimise motor blockade, optimise pain control and facilitate early mobilisation. These protocols included preoperative analgesia spinal anaesthesia with adjuncts and local infiltration techniques (Appendix). Surgery was performed as per individual surgeon’s routine practice. All hips were performed with a posterior approach or a variant of this (piriformis sparing posterior approach or Saving Piriformis plus Internus and Repairing Externus [SPAIRE] approach) and all knees were performed using a medial parapatellar approach, Haptic robotic technology (MAKO system, Stryker Corp, Mahwah, NJ) was selectively used for some of the hip and knee replacement cases. Most surgical implants were from the same supplier. All hip replacement cases used either fully cemented (Stryker Rimfit cup) or hybrid (Stryker Trident 1 or 2 cups) components all with a cemented Exeter stem. The majority of knee replacement cases used the Stryker Triathlon system with some cases using the Zimmer NexGen or Depuy PFC implants based on contracts of individual base trusts, All implants had a minimum 10A* ODEP rating.

#### Post-operative phase

Post-operative care was structured to support early mobilisation and safe discharge within an ambulatory pathway. Physiotherapy provision was extended to operate between 08:00 and 20:00, from the previous base trust timings of 08:00 until 1700, ensuring all patients were mobilised on the day of surgery. Patients underwent one or more physiotherapy sessions on the day of surgery, with progression of rehabilitation continued overnight by trained nursing staff.

Radiographic protocols were adapted to facilitate timely discharge. While radiographer presence was ensured during standard working hours, a pathway was introduced to allow safe discharge in the absence of immediate post-operative imaging. Patients were discharged without a radiograph where there were no clinical concerns regarding dislocation, malalignment or intra-operative complication. Arrangements were made for post-operative radiographs to be performed within two weeks at the patient’s base trust or local community facility.

Standardised, nurse– and physiotherapist-led discharge criteria were applied to all patients. These included demonstration of functional mobility appropriate to the planned discharge destination, including safe transfers and stair negotiation where required. Additional criteria included satisfactory wound assessment, haemodynamic stability, ability to tolerate oral intake, spontaneous voiding, and acceptable point-of-care blood results, including haemoglobin (Haemocue® >100 g/L) and capillary glucose control in patients with diabetes.

All patients received a standardised medication bundle including analgesia, antiemetics, laxatives, venous thromboembolism prophylaxis, and gastric protection. Pre-packed discharge medications, including pre-prescribed controlled drugs, were used to minimise delays. During the study period, patients were discharged with both modified-release and immediate-release oxycodone to support early mobilisation, with clear written instructions emphasising prompt de-escalation. In line with updated Medicines and Healthcare products Regulatory Agency guidance^(15)^, this protocol has subsequently been changed to avoid the use of modified-release opioids with no obvious detrimental effect on post-operative pain, day case rates or length of stay in subsequent audits performed to assess for the impact of this change in practice.

All patients receive a telephone call from SWAOC ward team the day after discharge, to advise regarding any concerns and collect data regarding pain scores and satisfaction.

For patients requiring overnight admission, senior ward cover was provided by registrar-level or consultant staff, with a predefined escalation pathway and formalised standard operating procedure for transfer to the base hospital in the event of complications.

### Data collection

Prospective data collection was embedded within the pathway from inception to facilitate iterative service evaluation. Demographic, perioperative and pathway metrics were recorded for all patients including ASA grade, BMI, length of stay, discharge timing, complications, and reattendance within 30 days. Structured telephone follow-up was undertaken at seven days post-operatively to assess patient satisfaction and pain control using simple Likert scale. Additional telephone follow-up at 14 days was introduced to evaluate ongoing analgesic requirements and successful opioid discontinuation.

Pre– and post-operative patient reported outcome measures (PROMs) were retrieved for a subset of 225 hip replacements conducted by the six surgeons comprising the Royal Devon University Hospital consultant group. Oxford hip scores (OHS) were collected preoperatively, and at 1 year postoperatively in line with pre-existing trust procedures. The OHS is a validated outcome measure used in the assessment of hip pain and function and is also embedded within the data collection of the National Joint Registry via the National PROMs Programme^(16, 17)^. Change scores were calculated (postoperative OHS – preoperative OHS) and compared to the nationally benchmarked of scores provided by NHS digital^(18)^.

Revision, reoperation and mortality rates from the first 2000 hip and knee replacements were assessed at two years post operation using electronic health records.

## Results

### Cohort characteristics

2000 procedures were performed in 1853 patients, including 1019 hip replacements, 825 knee replacements and 156 partial knee replacements. The mean age was 67.6 years (95% confidence interval (CI) 67.1, 68.0), with a range from 20 to 95 years) The majority of cases were ASA grade 2 (70.9%), with 12.8% ASA grade 1 and 16.3% Grade 3, and 9.8% of patients had diabetes (Table 1). ASA grade changed over time with the increasing inclusion of ASA 3 patients during the study period. (Figure 1)

**Figure 1.**
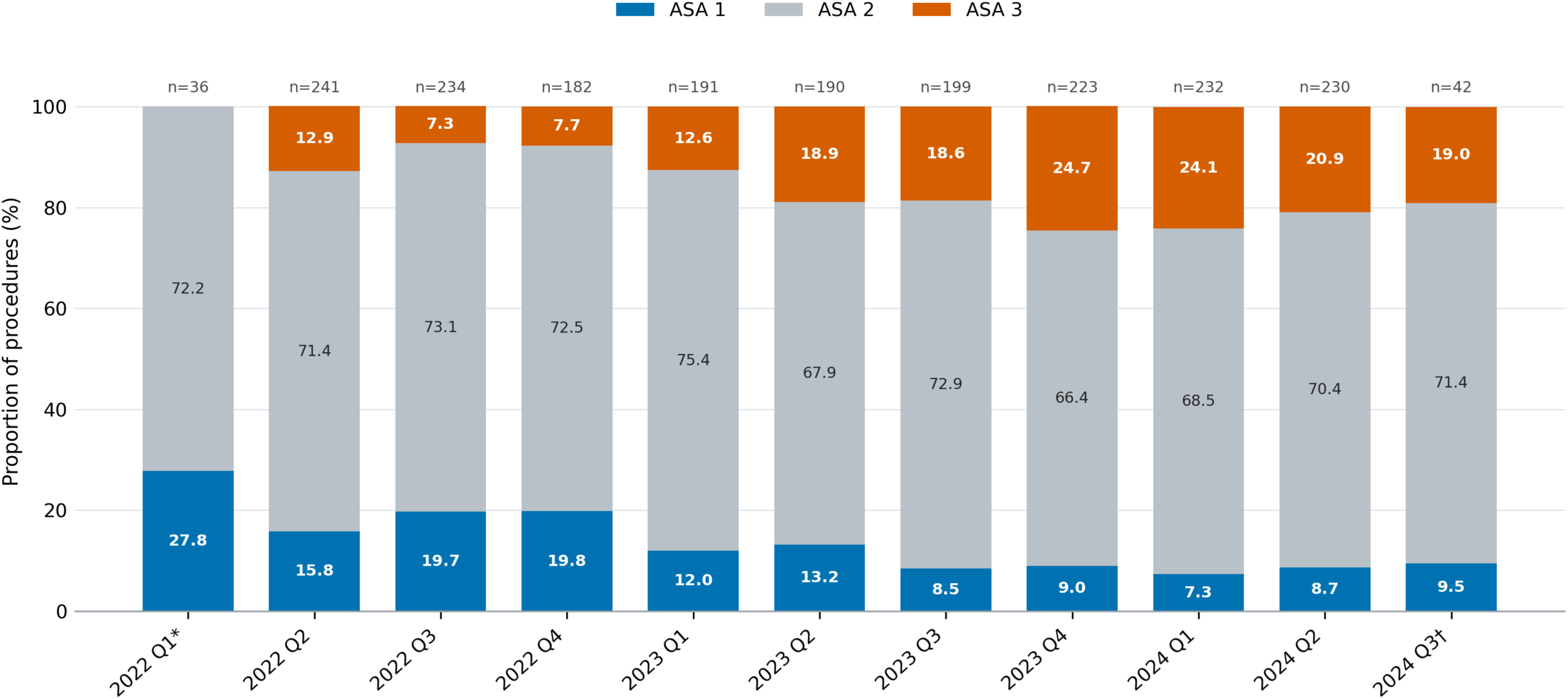
Quarterly ASA grade distribution across the first 2,000 procedures. Values within bars are percentages. Sample sizes are shown above each bar. *2022 Q1 includes March only; †2024 Q3 includes July only.

**Table 1.**
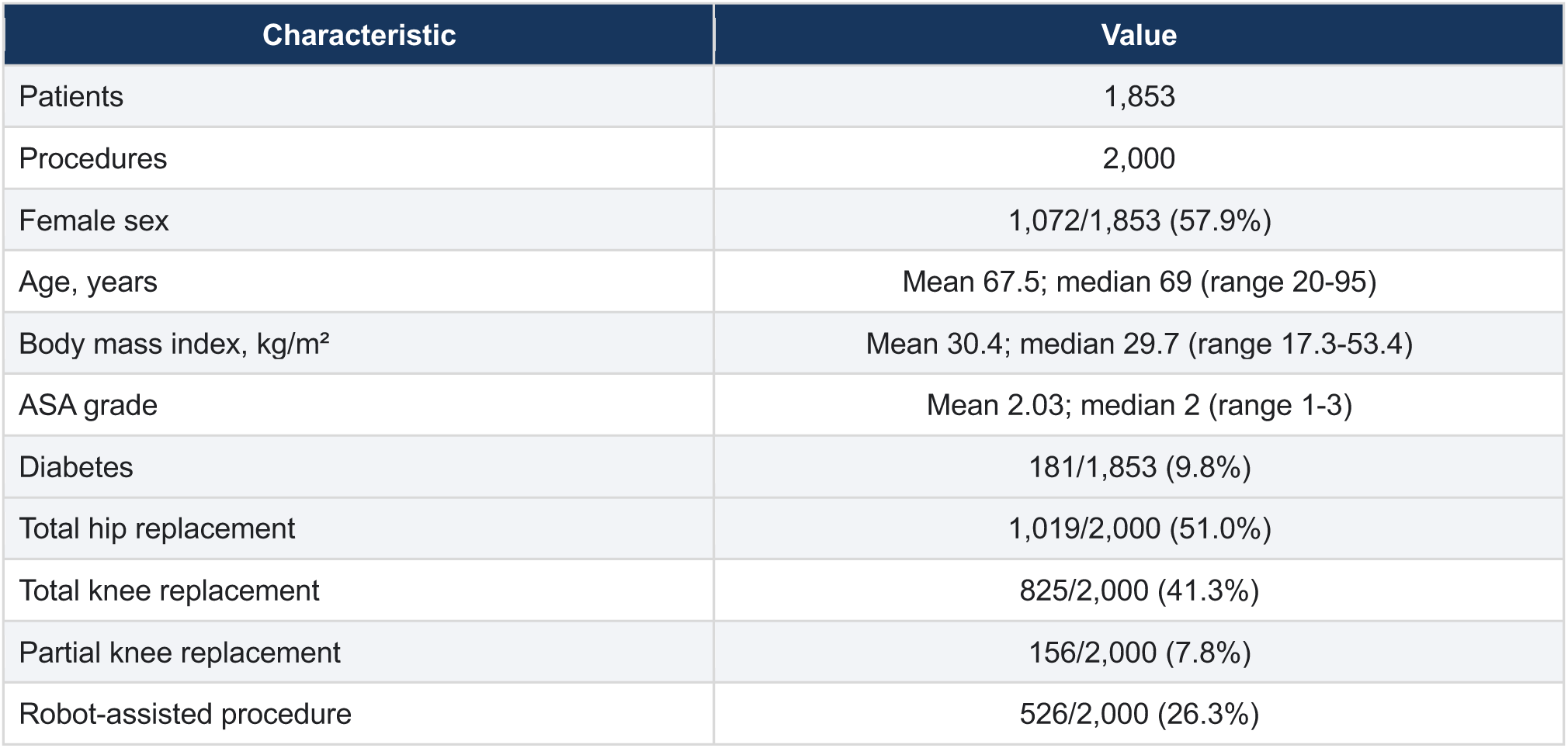
Cohort characteristics and operative mix. ASA, American Society of Anaesthesiologists physical status classification.

### Utilisation of Robotic assisted surgery

Whilst the majority of procedures at SWAOC were completed using conventional instrumentation, 526 (26.3%) underwent robotically assisted joint replacement procedures.

### Length of stay and discharge

Mean length of stay was 18.4 hours (95% CI 17.9, 18.9). A total of 57.1% of patients were discharged on the day of surgery, and 58.8% within 24 hours. Overall, 99.1% of patients were discharged by day one, with only 0.9% requiring admission beyond one night. (Table 2)

**Table 2.** Length of stay and discharge outcomes by procedure type and ASA grade. LOS, length of stay. ‡Interquartile range. §Range; Day 0 denotes discharge on the calendar day of surgery; <24 hours denotes elapsed time.

| **Panel A Outcomes by procedure group** |  |  |  |  |
| **Procedure group** | **Procedures, n** | **Median LOS, h** | **Discharged day 0** | **Discharged <24 h** |
|---|---|---|---|---|
| All procedures | 2,000 | 12.9 (10.7-26.7)‡ | 1,155 (57.8%) | 1,176 (58.8%) |
| Total hip replacement | 1,019 | 13.7 (6.3-201.7)§ | 506 (49.7%) | 546 (53.6%) |
| Total or partial knee replacement | 981 | 12.3 (7.0-150.2)§ | 605 (61.7%) | 630 (64.2%) |
| **Panel B Outcomes by ASA grade** |  |  |  |  |
| **ASA grade** | **Procedures, n** | **Mean age, years** | **Mean LOS, h** | **Overnight stay** |
| ASA 1 | 256 | 60.27 | 17.31 | 99 (38.7%) |
| ASA 2 | 1,418 | 68.04 | 18.22 | 599 (42.2%) |
| ASA 3 | 326 | 71.28 | 20.18 | 160 (49.1%) |

Increasing ASA grade was associated with a modest increase in length of stay; however, most patients, including those with ASA grade 3, were still discharged within 24 hours. (Table 2)

### Safety and complications

11 patients (0.6%) required transfer from SWAOC to the base Trust which offered a higher level of care within their index admission. A single patient within this group required a further trip to theatre for washout of a post-operative haematoma. Reasons for transfer included persistent post-operative wound ooze, persistent nausea and allergic reaction to prophylactic antibiotics.

In addition, 2 of these patients were transferred to the base Trust purely due to opening hours of SWAOC which is not staffed after lunchtime on Saturday.

Thirty-four patients (1.7%) reattended within 30 days. Of these, 22 required overnight admission. Four patients (0.2%) returned to theatre within 30 days, three for superficial wound washouts and one for an aspiration to exclude infection.

Of the original cohort of 2000, 1715 (85.8%) records were available for review at two years (918 total hip, 109 partial knee and 688 total knee replacements). 18 (1.1%) patients were deceased at time of review. 42 (2.5%) returned to theatre for revision or reoperation (12 (1.3%) total hip replacements, 27 (3.9%) knee replacements and 3 (2.8%) partial knee replacements). Revision/reoperation for infection occurred in 3 patients (0.2%). Within the knee replacement group, stiffness was the most common reason for reoperation, occurring in 16 cases, all patients within this group underwent a manipulation under anaesthetic. For hip replacements, the most common indication was dislocation in six cases, of which three underwent manipulation under anaesthetic and three received component revision. Of the revised/reoperated group, 16 index procedures were performed utilising robotic assistance (three hip and 13 knee replacements). (Table 3)

**Table 3.** 30-day reattendances and two-year revision or reoperation. DVT, deep-vein thrombosis. The two-year endpoint combines implant revision and non-revision reoperation, including manipulation under anaesthesia and wound washout.

| **Panel A 30-day reattendance** |  |  |  |
| **Outcome** | **n/N (%)** | **Detail** |  |
|---|---|---|---|
| Transfer to base hospital during index admission | 11/2,000 (0.6%) |  |  |
| Reattendance within 30 days | 34/2,000 (1.7%) | 22/34 (64.7%) required overnight admission |  |
| Return to theatre within 30 days | 4/2,000 (0.2%) | Three superficial wound washouts; one aspiration |  |
| Suspected infection among reattendances | 11/34 (32.4%) |  |  |
| Suspected DVT, pain or wound ooze | 12/34 (35.3%) | Four cases in each category |  |
| Other reattendance indications | 11/34 (32.4%) | Abdominal pain 3; arrhythmia 2; confusion 2; cardiac symptoms, fall, hypotension and nausea 1 each |  |
| **Panel B Two-year record review** |  |  |  |
| **Procedure group** | **Records reviewed, n** | **Revision or reoperation, n (%)** | **Predominant indication or clarification** |
| All procedures with records available | 1,715/2,000 (85.8%) | 42 (2.5%) | 18 deaths (1.1%); infection-related revision/reoperation 3 (0.2%) |
| Total hip replacement | 918 | 12 (1.3%) | Dislocation in 6: three closed manipulations and three component revisions |
| Total knee replacement | 688 | 27 (3.9%) | Stiffness in 16; all underwent manipulation under anaesthesia |
| Partial knee replacement | 109 | 3 (2.8%) | Pain/implant-related/other 2; haematoma washout 1 |

### Patient experience

Patient satisfaction was high, with 98.9% rating their experience as good (323/1830 (17.6%) or very good (1487/1830 (81.2%)). Most patients reported mild to moderate pain in the early postoperative period, with the majority reporting adequate pain control. (Table 4)

**Table 4.** Patient-reported experience, pain and Oxford Hip Score outcomes. Pain and satisfaction percentages for response categories use the number of respondents as the denominator; response rates use the full operative cohort. Knee replacement includes total and partial knee replacement. Higher Oxford Hip Scores indicate better hip pain and function.

| **Panel A Pain at seven days** |  |  |  |  |
| **Pain at seven days** | **All procedures** | **Hip replacement** | **Knee replacement** |  |
|---|---|---|---|---|
| Responded | 1904/2000 (95.2%) | 966/1019 (94.8%) | 938/981 (95.6%) |  |
| No pain | 108/1904 (5.7%) | 66/966 (6.8%) | 42/938 (4.5%) |  |
| Mild pain | 919/1904 (48.3%) | 527/966 (54.6%) | 392/938 (41.8%) |  |
| Moderate pain | 751/1904 (39.4%) | 335/966 (34.7%) | 416/938 (44.3%) |  |
| Severe pain | 126/1904 (6.6%) | 38/966 (3.9%) | 88/938 (9.4%) |  |
| **Panel B Satisfaction with the service at seven days** |  |  |  |  |
| **Service rating** | **All procedures** | **Hip replacement** | **Knee replacement** |  |
| Responded | 1830/2000 (91.5%) | 931/1019 (91.4%) | 899/981 (91.6%) |  |
| Very good | 1487/1830 (81.3%) | 764/931 (82.1%) | 723/899 (80.4%) |  |
| Good | 323/1830 (17.7%) | 160/931 (17.2%) | 163/899 (18.1%) |  |
| Reasonable | 18/1830 (1.0%) | 6/931 (0.6%) | 12/899 (1.3%) |  |
| Poor | 2/1830 (0.1%) | 1/931 (0.1%) | 1/899 (0.1%) |  |
| Good or very good | 1810/1830 (98.9%) | 924/931 (99.2%) | 886/899 (98.6%) |  |
| **Panel C Oxford Hip Score at one year in the Royal Devon subgroup** |  |  |  |  |
| **Measure** | **Paired observations, n** | **Preoperative, mean (SD)** | **One year, mean (SD)** | **Change, mean (SD)** |
| Oxford Hip Score | 225 | 15.74 (8.84) | 41.49 (9.27) | +25.75 (11.37) |

Among the subgroup assessed for opioid use, prior to guidelines, over 97% had discontinued modified release opioid analgesia by day 7, rising to over 98% by day 14.

### PROMs outcomes

Among the subgroup of 225 hip replacements with PROMs data, the mean Oxford Hip Score increased from 15.7 (SD 8.8) preoperatively to 41.5 (SD 9.3) at one year, with a mean improvement of 25.8 points (SD 11.4), indicating substantial improvement in patient-reported hip pain and function. (Table 4)

## Discussion

This service evaluation supports that high-volume, low-complexity ambulatory joint replacement can be delivered safely and effectively at scale within the NHS. The SWAOC model represents a departure from traditional approaches, in which ambulatory pathways are often restricted to selected low-risk patients^(4, 19)^. Instead, this model adopts an inclusive approach, whereby all patients are managed on an ambulatory pathway only switching to overnight care if discharge criteria are not fulfilled on the day of surgery By utilising a comprehensive, multi-disciplinary team review of outcomes and adjustment of protocols if required both patient safety and satisfaction can be provided at the highest level with outcomes reflecting an exemplary level of care delivery.

At a mid-term outcome of two years postoperatively in 2000 patients, this cohort report represents the largest series of ambulatory joint replacement performed in the NHS with previous authors presenting their outcomes from 301 and 53 day case knee replacements respectively ^(20, 21)^. A key finding is that patient pre-operative systemic health and comorbidity burden, as reflected by ASA grade, did not result in meaningful increases in length of stay. It was noted that as confidence in the protocols increased, surgery for more medically complex patients was organically introduced at SWAOC during our observation period and all patients, regardless of ASA grade, were included on the ambulatory pathway with no increase in mean length of stay. This challenges the prevailing assumption that ambulatory joint replacement should be limited to low-risk populations and supports a shift towards pathway-driven, rather than patient-selected models of care^(14, 22)^.

We have observed that discharge on either the same day, or following an overnight stay is expected on the ambulatory pathway with 99.1 % of patients successfully discharged within this time frame. 57.1% of patients were discharged on the same day as surgery and this is comparable to recent European data demonstrating 52% discharge rate on the day of surgery^(22)^. The reduction in length of stay observed in this study represents a substantial improvement compared to traditional inpatient pathways. This has important implications for system efficiency, particularly in the context of elective recovery. Reducing length of stay optimises bed availability, reduces cancellations, and enables higher surgical throughput^(7, 8)^. However, further gains can be achieved with systematic review evidence of knee and hip replacement in select American ambulatory centres, demonstrating up to a 90% rate of same day discharge in a selected patient cohort^(4)^.

Early in the service implementation it was recognised that the most common reason for a length of stay greater than zero or one day was inability to meet physiotherapy discharge criteria. In response to this, the service adapted to introduce extended hours physiotherapy, which has enabled most patients (97.6%) to mobilise and achieve discharge readiness within the intended timeframe. We recognise that expanding physiotherapy provision represents a challenge within the constraints of the NHS, where therapy services are already under significant pressure and workforce capacity is limited. However, these findings suggest that targeted investment in perioperative physiotherapy may be justified. Delays in mobilisation directly translate into increased bed occupancy, reduced surgical throughput, and higher overall system costs. In this context, relatively modest increases in therapy provision may yield significant benefits through reduced length of stay, improved patient flow, and enhanced efficiency of elective pathways. This supports the view that physiotherapy should be considered a critical enabler of ambulatory joint replacement, rather than a downstream resource, and warrants further formal health economic evaluation.

Importantly, these gains have been realised whilst retaining the very highest levels of patient outcomes. 30-day complication rates were low and comparable to those reported in the literature for both inpatient and ambulatory joint replacement. We have reported 1.7% 30-day reattendance, with European, American and Canadian ambulatory joint replacement centres reporting readmissions rates ranging from 2-6%^(5, 19, 20, 23)^. Revision/reoperation estimates for total hip replacement performed in SWAOC (1.3%) was in line with National Joint Registry (NJR) estimates of 0.79% at one year and 1.4% at three years^(24)^ for all implants combined, with manipulation for dislocation and wound washouts excluded, to be consistent with the NJR estimates, the SWAOC revision estimate was 0.76% at two years. For knee replacement a revision/reoperation rate of 3.9% is higher than the NJR figures of 0.49% at one year and 1.62% at three years^(24)^, however, on exclusion of manipulation under anaesthetic for stiffness and wound washout, also not used in NJR estimates, the SWAOC revision/reoperation estimate drops to 0.58% at two years. Taken together, these findings suggest that the SWAOC ambulatory joint replacement pathway can deliver substantial efficiency and length-of-stay benefits while maintaining early complication and revision outcomes that are comparable with contemporary published and registry benchmarks, provided differences in outcome definitions and case ascertainment are recognised.

Patient satisfaction was high, reflecting both the quality of care and the acceptability of early discharge. Patient-reported outcomes further support the effectiveness of the model, demonstrating substantial health gains following surgery. The average Oxford Hip Score improvement was 25.8 (SD 11.4) points at 1 year postoperatively which exceeds typical national benchmarks and indicating a high level of health gain. NHS digital report the average OHS health gain at 22.2 (SD 1.4) at 6 months in 2025^(18)^. These findings suggest that pathway optimisation, multidisciplinary working and standardisation may play a critical role in improving outcomes beyond those achieved through surgical technique alone^(25, 26)^.

From a system perspective, the SWAOC model aligns closely with national priorities around elective recovery, productivity and patient-centred care^(3, 8)^. The combination of high throughput, excellent outcomes and reduced resource utilisation suggests that dedicated elective hubs may represent a sustainable model for future service delivery.

This evaluation has several limitations. It was observational and descriptive, without a contemporaneous inpatient comparator group. Although outcomes were compared with published literature and registry benchmarks, these comparisons were not risk-adjusted and should be interpreted cautiously. While SWAOC used an inclusive ambulatory pathway, patients requiring higher levels of perioperative care were excluded, and selection decisions may have varied across referring Trusts and over time. The findings should therefore not be interpreted as evidence that all joint replacement patients are suitable for an ambulatory pathway. The pathway evolved during the study period as clinical experience increased, selection criteria broadened and operational processes changed. Secular trends, learning-curve effects and changes in perioperative practice may therefore have influenced outcomes. Longer-term event capture was incomplete, with 1715 of the original 2000 procedure records available for two-year review. Reoperations or complications treated outside the participating hospital systems may have been missed unless captured through linked systems or registry data. The revision/reoperation endpoint included both implant revision and non-revision procedures, including manipulation under anaesthetic and wound washout, limiting direct comparison with registry revision estimates. Follow-up PROMs data were available only from the Royal Devon University Hospital subgroup. Comparison with National PROMs programme data should be interpreted cautiously because the SWAOC PROMs sample was limited to one consultant group, was not risk-adjusted, and used a different follow-up timepoint from the national benchmark. These data provide supportive evidence that substantial patient-reported improvement was achieved, but they should not be interpreted as definitive evidence of superior PROMs performance. This evaluation did not include a formal health economic analysis. Although reduced length of stay may plausibly improve bed utilisation and throughput, the full costs of delivering the pathway, including extended therapy provision, staffing, infrastructure, follow-up and transfers, were not assessed. Finally, generalisability may be limited to centres able to provide ring-fenced elective capacity, senior perioperative decision-making, standardised anaesthetic and discharge protocols, extended physiotherapy provision and robust links with base hospitals.

## Conclusion

The South West Ambulatory Orthopaedic Centre demonstrates that ambulatory joint replacement can be delivered as the default model of care across a broad patient population within the NHS. Through pathway iterative innovation, standardisation, multidisciplinary collaboration and a focus on patient experience, this model achieves excellent clinical and patient-reported outcomes while reducing system burden. This approach represents a scalable and transferable blueprint for high-volume, low-complexity elective orthopaedic care and offers a compelling model for future NHS service delivery.

## Supporting information

CREDIT Statement of Contribution

## Data Availability

All data produced in the present study are available upon reasonable request to the authors

## Appendices

Standardised Operating Procedure for Anaesthetic Practice at the SWAOC

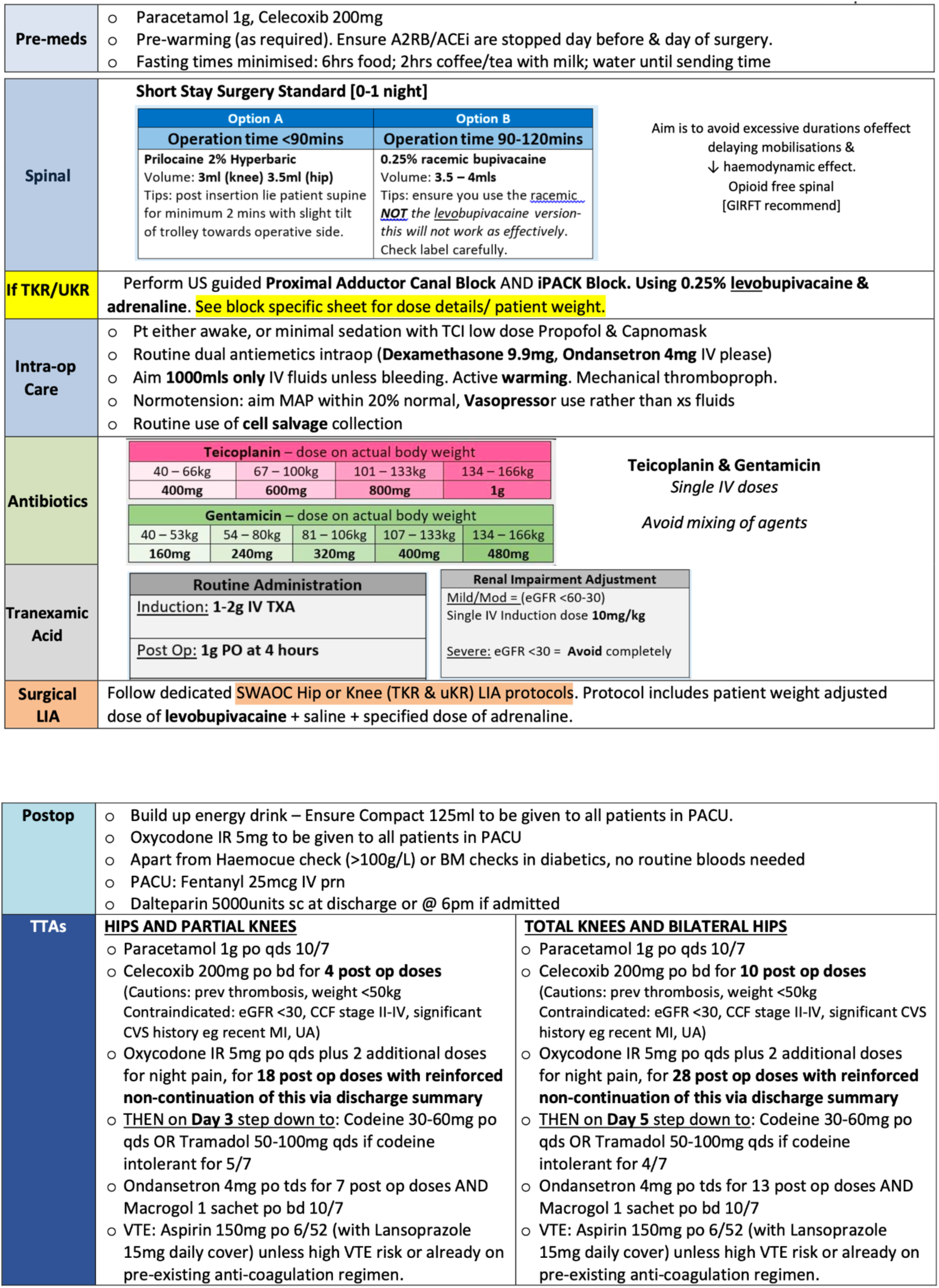

