## Supplementary material for "Ambulatory Hip and Knee Joint Replacement at Scale in the NHS: A Service Evaluation of the South West Ambulatory Orthopaedic Centre": CREDIT Statement of Contribution

Highlighted in bold are full authors. The remaining people are collaborators and are to be acknowledged in the final report

| **Role** | ***Description*** | **By-Band-Sleeve contributors** |
| --- | --- | --- |
| **Conceptualisation** | Ideas; formulation or evolution of overarching research goals and aims. | **AM Kassam, M Stocker, N Mathieu, J Howell** |
| **Data curation** | Management activities to annotate (produce metadata), scrub data and maintain research data (including software code, where it is necessary for interpreting the data itself) for initial use and later re-use. | **R Jones, JT Evans, JP Evans, SE Lamb** |
| **Formal analysis** | Application of statistical, mathematical, computational, or other formal techniques to analyse or synthesize study data. | **SJ Whitehouse (lead - statistical)** |
| **Project administration** | Management and coordination responsibility for the research activity planning and execution. | **P Budden**, **S Butler**, **S Lewis**, E Uy, K Littlejohns, O Haynes, MJ Wilson, MW Hubble, J Charity, M Panteli, AD Toms, JR Phillips, HB Waterson, VI Mandalia, SF Middleton, L Brunton, A Temple, A Sims, N Ahearne, M Hockings, R Lofthouse, D Isaac, B Bradley, J Maggs, B Bolland, A Stevenson, W Griffiths Jones, R Abed, A Robertson |

**Note: report authors are shown in bold type**
